# Perihepatic adhesions in women undergoing laparoscopy for infertility at a tertiary hospital in Ghana: documented frequency and association with tubal and pelvic disease

**DOI:** 10.64898/2026.12.01.26369418

**Authors:** BenBlay Ofosu Barko, Stephen Ansah Asamoah, John Jude Annan, Akwasi Baafuor Opoku, Kwabena Achamfour Ababio, Aisha Ali Issaka, Kwasi Ampem Darkwa, Sarah G. Bell, Rex Mawuli Kwadjo Djokoto

## Abstract

**Background:** Perihepatic (Fitz-Hugh–Curtis) adhesions mark past upper genital tract infection and are often found incidentally at infertility laparoscopy, but Ghanaian data are scarce. We determined how often they were documented at infertility laparoscopy in a Ghanaian tertiary hospital and examined their association with tubal and pelvic findings and clinical history.

**Methods:** We analysed 397 diagnostic laparoscopies with chromopertubation for infertility, performed from January 2023 to August 2026 and recorded in the Komfo Anokye Teaching Hospital Minimally Invasive Gynaecological Surgery Registry, Kumasi. Perihepatic adhesion status was analysed only where it was documented, and missing status was never treated as absence. Groups were compared with Fisher’s exact and Mann–Whitney U tests.

**Results:** Perihepatic adhesion status was documented in 120 of 397 records (30.2%): none from 2023–2024, 54 of 129 (41.9%) from 2025, and 66 of 67 (98.5%) from 2026. Adhesions were present in 34 of 120 (28.3%; 95% confidence interval 20.5–37.3), and in 15 of 66 (22.7%) in 2026, when recording was almost complete. Pelvic or abdominal adhesions were more frequent when perihepatic adhesions were present (29/32, 90.6% vs 49/78, 62.8%; crude odds ratio 5.65, 95% confidence interval 1.54–31.50). Hydrosalpinx, absent dye spillage, and tubal occlusion did not differ. In an exploratory comparison, median age at menarche was lower with perihepatic adhesions (13 vs 14 years; p = 0.014). Self-reported pelvic inflammatory disease, sexually transmitted infection, ectopic pregnancy, and termination were not associated, but these comparisons involved only 15 and 52 women.

**Conclusions:** About one in four women with documented status had perihepatic adhesions, which were crudely associated with pelvic or abdominal adhesions, possibly confounded by previous surgery. Because status was missing for 70% of records, these are documented proportions rather than prevalence. Structured recording of the upper abdomen at every infertility laparoscopy is needed.

## Introduction

Fitz-Hugh–Curtis syndrome is perihepatitis, an inflammation of the liver capsule and adjacent peritoneum that complicates pelvic inflammatory disease (PID) [1]. The acute phase presents with right upper quadrant pain that can mimic biliary or gastrointestinal disease. It resolves, leaving fibrous, string-like (‘violin-string’) adhesions between the liver capsule and the anterior abdominal wall or diaphragm. Many women never develop upper abdominal symptoms, so the adhesions are often discovered incidentally during laparoscopy [1]. Chlamydia trachomatis is now regarded as the commonest causal organism, followed by Neisseria gonorrhoeae [1,2], and recent reports continue to describe diagnostic confusion with conditions such as acute appendicitis in young women [3]. Perihepatic adhesions are therefore generally regarded as a possible marker of previous upper genital tract infection, particularly PID, although other inflammatory and non-infectious causes have also been described. They have been reported in genital tuberculosis [4,5], and a study of women undergoing laparoscopic sterilisation found them in some women without laparoscopic evidence of PID, leading the authors to conclude that PID may not be their only cause [6].

In sub-Saharan Africa, tubal damage after pelvic infection is the commonest cause of female infertility, and laparoscopy with dye testing is central to its evaluation [7]. Perihepatic adhesions were found in 25.5% of 208 women having infertility laparoscopy in Yaoundé [7]. An early series from the Douala Gynaeco-Obstetric and Paediatric Hospital in Cameroon reported them in 5 of 19 women (26.3%) having laparoscopy for infertility, although that figure rests on very small numbers [8]. In a series of 315 infertile Indonesian women, Fitz-Hugh–Curtis findings were strongly associated with hydrosalpinx (odds ratio 7.87) [9], and an incidental case in a Nigerian woman with tubal-factor infertility after PID has been reported [10]. In women with PID, laparoscopically confirmed perihepatitis has been linked to more severe pelvic adhesions (moderate-to-severe in 70% of women with perihepatitis and salpingitis versus 35% of women with salpingitis alone) and to a higher frequency of antibody to the chlamydial 60 kDa heat-shock protein [11]. These observations raise the possibility that perihepatic adhesions identify a subgroup of women with a more adhesion-prone, immunologically driven form of past infection.

KATH is a tertiary referral hospital in Kumasi that has offered diagnostic laparoscopy for many years. Its earlier series of 391 diagnostic laparoscopies for infertility (2010–2019) found blockage of one or both tubes in 73.7% of women and pelvic adhesions in 47.1% [12]. That study described tubal and pelvic abnormalities but did not specifically assess perihepatic adhesions. The present study builds on it by examining the upper abdominal findings and their relation to tubal and pelvic disease, in a registry with predefined fields and more recent cases. We are not aware of a Ghanaian report that has set out how often perihepatic adhesions are documented at infertility laparoscopy or how they relate to tubal disease and clinical history. Because such adhesions are seen only when the upper abdomen is deliberately inspected and recorded, a registry offers a practical way to close that gap.

We therefore used the KATH-MIGS Registry to (i) determine what proportion of women having infertility laparoscopy had perihepatic adhesions, (ii) compare tubal findings (hydrosalpinx, blockage and dye spillage) between women with and without perihepatic adhesions, (iii) examine whether perihepatic adhesions are associated with pelvic adhesions and poor positioning of the tube relative to the ovary, and (iv) examine which clinical factors (previous PID or sexually transmitted infection [STI], previous ectopic pregnancy, termination of pregnancy and number of sexual partners) are associated with them.

## Materials and methods

### Study design and setting

This was a single-centre cross-sectional analysis of records in the Komfo Anokye Teaching Hospital Minimally Invasive Gynaecological Surgery (KATH-MIGS) Registry, a hospital-based registry of minimally invasive gynaecological procedures established in the Directorate of Obstetrics and Gynaecology at Komfo Anokye Teaching Hospital (KATH), Kumasi. KATH is a tertiary referral hospital that receives patients from the Ashanti Region and other parts of Ghana. The registry includes diagnostic and operative laparoscopy and hysteroscopy, and combines a retrospective review of existing clinical records of procedures performed from 1 January 2023 with prospective data collection. Trained doctors extract data from theatre registers, case notes and electronic records into a standardised electronic case report form in REDCap; the forms also capture a structured preoperative history and the operative findings. This analysis used the registry export of 24 September 2026, which contained 605 records of procedures performed from 2 January 2023 to 31 August 2026. Reporting follows the Strengthening the Reporting of Observational Studies in Epidemiology (STROBE) statement [13] (S1 Checklist).

## Study population

Of the 605 registry records, 408 were diagnostic laparoscopies with chromopertubation. The analytic cohort comprised the 397 of these in which tubal patency assessment for infertility was recorded as the preoperative indication, with surgery dates from January 2023 to August 2026 (82 in 2023, 119 in 2024, 129 in 2025 and 67 in 2026). The unit of analysis is the registry record. Cohort membership was defined by the indication documented for the procedure, which is different from the separate infertility-history question on the case report form, which records the woman’s own answer (yes, no or do not know). The two can disagree: the question may have been asked at a different point or in different words, a woman may not know how her condition has been classified, and a procedure may have been booked for infertility in the course of a broader work-up. We could not resolve these discrepancies from the data, and we therefore call this variable self-reported infertility history.

## Variables and definitions

Perihepatic adhesions were defined as adhesions between the liver capsule and the anterior abdominal wall or diaphragm, identified by the operating surgeon on direct laparoscopic inspection of the upper abdomen. No uniform diagnostic criteria were imposed on the surgeons, and severity was not graded. The registry data dictionary provides separate codes for present, absent, not assessed and not documented. In this analysis, records coded as not assessed or not documented were treated as missing and were excluded from comparisons. Missing status was never classified as absence of adhesions.

Tubal and pelvic findings, taken from the operative note, were hydrosalpinx; absence of dye spillage at chromopertubation; proximal and distal tubal occlusion, each recorded for the left and right tube; pelvic or abdominal adhesions; and poor tubo-ovarian orientation (an abnormal relationship between the fimbrial end of the tube and the ovary), recorded separately for each side. Clinical and reproductive variables, taken from the history, were age, gravidity, parity, age at menarche, cycle length, self-reported PID, self-reported STI, previous ectopic pregnancy, previous termination of pregnancy and number of sexual partners in the previous six months. Sociodemographic characteristics (marital status, education, religion, residence, region, ethnicity and occupation) were extracted for description.

## Statistical analysis

Categorical variables are presented as counts and percentages, using the number of records with the variable available as the denominator. Continuous variables are presented as medians with interquartile ranges (IQR). The proportion of records with perihepatic adhesions was calculated among records with documented status, with exact (Clopper–Pearson) 95% confidence intervals, and is reported as a documented proportion, not as a prevalence for the whole cohort. Documentation was tabulated by year of surgery.

For the comparison of tubal and pelvic findings, each analysis used only records in which both perihepatic status and the finding were recorded (complete-case, pairwise), so denominators differ between rows. Crude odds ratios (cOR) with conditional exact 95% confidence intervals and two-sided Fisher’s exact p-values compared women with and without perihepatic adhesions. Continuous clinical variables were compared between the two groups with the Mann–Whitney U test. Multivariable models and multiple imputation were not undertaken because the numbers with complete data were too small to support them. A p-value below 0.05 was taken as statistically significant, and no formal adjustment for multiple testing was applied; the implications are considered in the Discussion. As a supplementary descriptive check, the proportions documented in 2025 and 2026 were compared with Fisher’s exact test. Analyses followed the registry statistical analysis plan. Analyses were performed in Stata version 17 (StataCorp LLC, College Station, TX, USA).

## Ethical considerations

The KATH-MIGS Registry protocol was registered with the KATH Research and Development Unit and approved by the KATH Institutional Review Board (reference KATH IRB/AP/089/26; 10 July 2026). The Institutional Review Board waived the requirement for informed consent for the retrospective record review because the study used existing clinical information, posed minimal risk, and could not practicably involve contacting every patient. Registry data collectors, who are clinicians in the Directorate, had access to identifying information during data abstraction. Direct identifiers were held separately from research data in a restricted identification log, the dataset used for this analysis was de-identified, and no identifiable information is reported. The de-identified registry export analysed here was generated on 24 September 2026. The study was conducted in accordance with the Declaration of Helsinki.

## Results

### Sociodemographic and reproductive profile

Among the 357 records with age available, the median age was 33 years (IQR 30–37). Sociodemographic information other than age was available for 67–68 of the 397 records. Among records with marital-status data, most participants were married (49/68, 72.1%). Half of those with education data had tertiary education (34/68, 50.0%). Most were Christian (58/68, 85.3%), lived in an urban area (67/68, 98.5%), and were from the Ashanti Region (57/68, 83.8%). Akan was the most frequently recorded ethnicity (39/67, 58.2%). Trading and other occupations were each reported for 21/68 records (30.9%); public and private employment were reported for 17.6% and 13.2%, respectively. Because these fields were missing for most records, these distributions describe only the records with available data and should not be generalised to the full cohort (Table 1).

**Table 1.** Sociodemographic characteristics of the analytic cohort (N = 397 registry records)

| **Characteristic** | **Available / missing, n** | **n (%) or median (IQR)** |
|---|---|---|
| Age, years, median (IQR) | 357 / 40 | 33 (30–37) |
| **Marital status** | 68 / 329 |  |
| Married |  | 49 (72.1) |
| Single |  | 18 (26.5) |
| Divorced |  | 1 (1.5) |
| **Education** | 68 / 329 |  |
| Tertiary |  | 34 (50.0) |
| SHS/SSS/vocational |  | 13 (19.1) |
| Primary |  | 10 (14.7) |
| JHS/JSS |  | 7 (10.3) |
| No formal education |  | 4 (5.9) |
| **Religion** | 68 / 329 |  |
| Christian |  | 58 (85.3) |
| Muslim |  | 10 (14.7) |
| **Residence** | 68 / 329 |  |
| Urban |  | 67 (98.5) |
| Rural |  | 1 (1.5) |
| **Region** | 68 / 329 |  |
| Ashanti |  | 57 (83.8) |
| Other regions |  | 11 (16.2) |
| **Ethnicity** | 67 / 330 |  |
| Akan |  | 39 (58.2) |
| Other (source-coded) |  | 21 (31.3) |
| Hausa |  | 2 (3.0) |
| Guan |  | 2 (3.0) |
| Ga |  | 2 (3.0) |
| Ewe |  | 1 (1.5) |
| **Occupation** | 68 / 329 |  |
| Trading |  | 21 (30.9) |
| Other (source-coded) |  | 21 (30.9) |
| Public employee |  | 12 (17.6) |
| Private employee |  | 9 (13.2) |
| Unemployed |  | 2 (2.9) |
| Student/apprentice |  | 1 (1.5) |
| Artisan |  | 1 (1.5) |
| Farming/fishing |  | 1 (1.5) |

Percentages use the non-missing denominator. Sociodemographic fields other than age were recorded for only 67–68 of 397 records, and their distributions should not be generalised to the full cohort. IQR, interquartile range; JHS/JSS, junior high/junior secondary school; SHS/SSS, senior high/senior secondary school.

Among the 68 records with reproductive and selected clinical data, median gravidity was 1 (IQR 0–2), and median parity was 0 (IQR 0–0); 51 (75.0%) were nulliparous. Median age at menarche was 14 years (IQR 13–15; n=66), and median cycle length was 28 days (IQR 28–29; n=63). Infertility was recorded in 40/68 (58.8%); among these 40 records, 22 (55.0%) indicated primary infertility, 11 (27.5%) secondary infertility, and 7 (17.5%) “do not know.” Infertility duration was available for 32 records, with a median of 4 years (IQR 3–7). A history of termination was reported in 17/68 (25.0%), ectopic pregnancy in 3/68 (4.4%), and self-reported PID and STI in 2/68 (2.9%) each. Most records indicated one sexual partner in the preceding six months (65/68, 95.6%), and 21/68 (30.9%) reported prior laparotomy. These findings should be interpreted in light of the substantial missingness in the reproductive and clinical variables (Table 2).

**Table 2.** Reproductive and selected clinical characteristics (N = 397 registry records)

| **Characteristic** | **Available / missing, n** | **n (%) or median (IQR)** |
|---|---|---|
| Gravidity, median (IQR) | 68 / 329 | 1 (0–2) |
| Parity, median (IQR) | 68 / 329 | 0 (0–0) |
| Nulliparous |  | 51 (75.0) |
| Age at menarche, years, median (IQR) | 66 / 331 | 14 (13–15) |
| Cycle length, days, median (IQR) | 63 / 334 | 28 (28–29) |
| **Self-reported infertility history** | 68 / 329 |  |
| Yes |  | 40 (58.8) |
| No |  | 9 (13.2) |
| Do not know |  | 19 (27.9) |
| **Type of infertility (among Yes)** | 40 / – |  |
| Primary |  | 22 (55.0) |
| Secondary |  | 11 (27.5) |
| Do not know |  | 7 (17.5) |
| Infertility duration, years, median (IQR) | 32 / 365 | 4 (3–7) |
| Previous termination of pregnancy | 68 / 329 | 17 (25.0) |
| Previous ectopic pregnancy | 68 / 329 | 3 (4.4) |
| Self-reported PID | 68 / 329 | 2 (2.9) |
| Self-reported STI | 68 / 329 | 2 (2.9) |
| **Sexual partners in previous 6 months** | 68 / 329 |  |
| 0 |  | 2 (2.9) |
| 1 |  | 65 (95.6) |
| 2 |  | 1 (1.5) |
| Previous laparotomy | 68 / 329 | 21 (30.9) |

Percentages use non-missing, field-specific denominators. The cohort was selected by the documented indication for the procedure rather than by the separate self-reported infertility-history response. Type of infertility is summarised among the 40 records answering yes to infertility history. IQR, interquartile range; PID, pelvic inflammatory disease; STI, sexually transmitted infection.

## Perihepatic adhesions and documentation by year

Perihepatic-adhesion status was not recorded for any of the 201 records from 2023 and 2024. Recording improved in subsequent years, with status documented for 54/129 records (41.9%) in 2025 and 66/67 (98.5%) in 2026. Among records with documented status, adhesions were noted in 19/54 (35.2%) in 2025 and 15/66 (22.7%) in 2026. Overall, adhesions were documented in 34/120 records with recorded status (28.3%). However, status was missing for 277 of 397 records, and documentation varied substantially by year; therefore, this proportion does not estimate prevalence in the full cohort. Missing status was not classified as absence of adhesions. (Table 3)

**Table 3.** Documentation of perihepatic-adhesion status by year of surgery

| **Year of surgery** | **Cohort, n** | **Status recorded, n (%)** | **Adhesions present, n (%)** | **Adhesions absent, n (%)** | **Status missing, n** |
|---|---|---|---|---|---|
| 2023 | 82 | 0 (0.0) | – | – | 82 |
| 2024 | 119 | 0 (0.0) | – | – | 119 |
| 2025 | 129 | 54 (41.9) | 19 (35.2) | 35 (64.8) | 75 |
| 2026 | 67 | 66 (98.5) | 15 (22.7) | 51 (77.3) | 1 |
| Total | 397 | 120 (30.2) | 34 (28.3) | 86 (71.7) | 277 |

Percentages for status recorded use the cohort in each year; percentages for adhesions present and absent use the records with recorded status. A dash indicates that no status was recorded in that year. Missing status was not classified as absence of adhesions, and 34/120 (28.3%) is a documented proportion, not a prevalence estimate for all 397 records. The 2026 row covers January to August.

## Tubal and pelvic findings by perihepatic status

Among records with available data, pelvic or abdominal adhesions were more frequently documented in cases with perihepatic adhesions than in those without them (29/32 [90.6%] vs 49/78 [62.8%]; crude OR [cOR] 5.65, exact 95% CI 1.54–31.50; Fisher’s exact p=0.005). No statistically significant differences were observed for hydrosalpinx, absent dye spillage, tubal occlusion, or poor tubo-ovarian orientation (all p>0.05). Although several of these findings were more frequent in the perihepatic-adhesion group, their confidence intervals were wide and included the null. Denominators varied across findings because data availability differed (Table 4).

**Table 4.** Tubal and pelvic findings by documented perihepatic-adhesion status

| **Finding** | **Perihepatic adhesions present, n/N (%)** | **Perihepatic adhesions absent, n/N (%)** | **Crude OR (exact 95% CI)** | **Fisher p** |
|---|---|---|---|---|
| Pelvic/abdominal adhesions | 29/32 (90.6) | 49/78 (62.8) | 5.65 (1.54–31.50) | 0.005 |
| Hydrosalpinx | 13/21 (61.9) | 34/63 (54.0) | 1.38 (0.45–4.42) | 0.616 |
| No dye spillage | 17/31 (54.8) | 52/82 (63.4) | 0.70 (0.28–1.78) | 0.517 |
| Proximal left tubal occlusion | 9/13 (69.2) | 25/44 (56.8) | 1.69 (0.40–8.70) | 0.529 |
| Proximal right tubal occlusion | 9/14 (64.3) | 24/42 (57.1) | 1.34 (0.33–6.03) | 0.759 |
| Distal left tubal occlusion | 4/12 (33.3) | 12/44 (27.3) | 1.33 (0.25–6.16) | 0.726 |
| Distal right tubal occlusion | 4/11 (36.4) | 12/39 (30.8) | 1.28 (0.23–6.26) | 0.728 |
| Poor left tubo-ovarian orientation | 10/19 (52.6) | 20/68 (29.4) | 2.63 (0.82–8.60) | 0.099 |
| Poor right tubo-ovarian orientation | 8/17 (47.1) | 21/71 (29.6) | 2.10 (0.61–7.11) | 0.250 |

Each row includes only records with both perihepatic status and the listed finding recorded, so denominators vary. The odds ratio compares the odds of the finding among records with perihepatic adhesions with the odds among records without them. Confidence intervals are conditional exact; p-values are two-sided Fisher exact tests. The no-spillage row uses “No” in the dye-spillage field as the finding. CI, confidence interval; OR, odds ratio.

## Clinical and reproductive factors

Age at menarche was lower among records with documented perihepatic adhesions than among those without adhesions (median 13 years [IQR 12–14] vs 14 years [IQR 13–16]; p=0.014). No statistically significant differences were observed in age, gravidity, parity, cycle length, self-reported PID or STI, prior ectopic pregnancy, termination history, or number of sexual partners in the previous six months (all p>0.05). The available sample sizes varied across factors, and some comparisons were based on small numbers; findings should therefore be interpreted cautiously (Table 5).

**Table 5.** Clinical and reproductive factors by documented perihepatic-adhesion status

| **Factor** | **Perihepatic adhesions present** | **Perihepatic adhesions absent** | **p-value** |
|---|---|---|---|
| Age, years, median (IQR) | n = 32; 32 (28–37) | n = 80; 33 (30–36) | 0.425 |
| Gravidity, median (IQR) | n = 15; 1 (0–3) | n = 52; 1 (0–2) | 0.838 |
| Parity, median (IQR) | n = 15; 0 (0–0) | n = 52; 0 (0–1) | 0.560 |
| Age at menarche, years, median (IQR) | n = 14; 13 (12–14) | n = 51; 14 (13–16) | 0.014 |
| Cycle length, days, median (IQR) | n = 10; 28 (28–31) | n = 52; 28 (28–29) | 0.622 |
| Self-reported PID, n/N (%) | 1/15 (6.7) | 1/52 (1.9) | 0.400 |
| Self-reported STI, n/N (%) | 1/15 (6.7) | 1/52 (1.9) | 0.400 |
| Prior ectopic pregnancy, ≥1, n/N (%) | 1/15 (6.7) | 2/52 (3.8) | 0.539 |
| Termination history, ≥1, n/N (%) | 3/15 (20.0) | 13/52 (25.0) | 1.000 |
| Sexual partners in previous 6 months, median (IQR) | n = 15; 1 (1–1) | n = 52; 1 (1–1) | 0.769 |

Continuous variables are shown as number of records with data; median (IQR), and were compared with the Mann–Whitney U test. Binary variables were compared with two-sided Fisher exact tests. All tests are unadjusted and exploratory. IQR, interquartile range; PID, pelvic inflammatory disease; STI, sexually transmitted infection.

## Discussion

In this registry-based analysis of 397 infertility laparoscopies from a Ghanaian tertiary hospital, perihepatic adhesions were documented in 28.3% of the 120 records (30.2% of the cohort) in which their status was recorded. The best-supported finding was a crude association between perihepatic adhesions and pelvic or abdominal adhesions (90.6% vs 62.8%; cOR 5.65). Hydrosalpinx, absent dye spillage and tubal occlusion did not differ between groups, whereas poor tubo-ovarian orientation showed a consistent but imprecise tendency to be more frequent. Among clinical factors, only earlier menarche differed, which we regard as exploratory. The dominant feature of the dataset was missing documentation, and it shapes every interpretation that follows.

## How common are perihepatic adhesions, and what does the documented proportion mean?

The documented proportion of 28.3% (95% CI 20.5–37.3) is of the same order as the 25.5% reported from Yaoundé [7] and the 26.3% (5 of 19 women) from the early Douala series [8]. Both Cameroonian series are infertility-laparoscopy cohorts from referral hospitals in a region where post-infectious tubal damage is the main cause of infertility, so the similarity is reassuring. It should not be read as showing that the underlying prevalences are alike. Our denominator is the minority of records with documented status, the Douala figure rests on 19 women, and the three settings differ in case mix and in how perihepatic adhesions were defined and recorded. The same caution applies to the wide range reported for perihepatitis among women with PID, which has been put at 4–30% depending on the diagnostic criteria used [6].

Our own data show how documentation can move an estimate. The documented proportion fell from 35.2% in 2025, when status was recorded for 41.9% of women, to 22.7% in 2026, when it was recorded for 98.5%. The difference was not statistically significant (p=0.156), so it may be chance. Its direction is, however, what one would expect if surgeons were more likely to write down adhesions that they saw than to record their absence while documentation was still partial, which would inflate the proportion in those years. On that reading, the 2026 estimate of 22.7% (95% CI 13.3–34.7) is probably the more credible single figure, though it rests on only 66 women. The absence of any recorded status in 2023 and 2024 most likely reflects the lack of a dedicated field in routine operative notes and not an absence of disease. The near-complete recording in 2026 shows that systematic documentation is feasible in this service.

A perihepatic adhesion identifies only those women in whom a past upper genital tract infection reached the liver capsule. A frequency of roughly one in four among infertile women is therefore compatible with a considerable background burden of past upper genital tract infection, in keeping with the accepted role of C. trachomatis and N. gonorrhoeae in tubal infertility [1,2,7]. Without microbiology, serology or histology, we cannot separate infectious from other causes, and tuberculous disease [4,5] and non-PID mechanisms [6] remain possible in some women. An early series of infertile women with a history of PID illustrates how the finding tracks infection-related damage: violin-string adhesions were seen in 15 of them, whereas none of 13 women with proximal tubal obstruction, and none of 7 with periadnexal adhesions and patent tubes (all without prior surgery or endometriosis), had them [14].

## Perihepatic adhesions as a marker of more extensive adhesive disease

The association between perihepatic and pelvic or abdominal adhesions was the clearest result. Pelvic or abdominal adhesions were documented in 70.9% (78/110) of women with both findings recorded, which lies within the range reported in other infertility-laparoscopy series: 47.1% at KATH in 2010–2019 [12], 55.0% in an older Nigerian series [15] and 83.7% in Yaoundé [7]. A recent Nigerian series of 384 women having gynaecological laparoscopy found intraperitoneal adhesions in 49.2% overall [16], and another Nigerian series found them in 72.7% of women with previous surgery [17]. Against that background, 90.6% in women with perihepatic adhesions is high, and the direction agrees with the study of women with PID in which moderate-to-severe pelvic adhesions were more frequent when perihepatitis was present (70% vs 35%) [11].

Several explanations are plausible, and none can be tested with these data. Both sets of adhesions may be consequences of the same infection, because perihepatic adhesions indicate spread of infection or inflammation beyond the tubes to the peritoneal surfaces. A host-response component is also possible: in the PID study, antibody to the chlamydial 60 kDa heat-shock protein was found in 67% of women with perihepatitis and salpingitis and in 28% of those with salpingitis alone [11], which is consistent with a more intense immune-mediated fibrotic response in some women. Detection may also play a part, since a surgeon who finds dense pelvic adhesions may look more carefully at the upper abdomen; the near-universal recording in 2026 limits, but cannot exclude, this possibility. What we observed is an association. The study cannot show that perihepatic adhesions arise from more severe PID, or that they independently predict extensive pelvic adhesive disease.

Two cautions apply. The pelvic/abdominal adhesion variable is broad and includes post-operative adhesions as well as infective ones. Nearly one-third (30.9%) of women with history data had a previous laparotomy, and prior surgery is a strong determinant of adhesions at laparoscopy [17]. The odds ratio is crude because the number of women with both exposure and history data was too small for adjustment, so previous abdominal surgery may confound it. The confidence interval is also wide (1.54–31.50), because only 3 of 32 women with perihepatic adhesions lacked pelvic adhesions. We therefore read the result as a crude and imprecisely estimated association. Its practical message is modest: perihepatic adhesions seen at the start of an infertility laparoscopy are a prompt to assess the pelvis and tubes carefully.

## Tubal findings: why no clear association was seen

We found no significant association between perihepatic adhesions and hydrosalpinx (61.9% vs 54.0%; cOR 1.38, 95% CI 0.45–4.42). A series of 315 infertile Indonesian women reported a strong association (odds ratio 7.87) [9]. The proportion with hydrosalpinx among women with Fitz-Hugh–Curtis findings was similar in that series (64.5%) and here (61.9%), so the contrast lies in the comparison group, in which 54.0% of our women without perihepatic adhesions also had hydrosalpinx. Hydrosalpinx was recorded in 56.0% (47/84) of women with recorded data here, compared with 21.6% in Yaoundé [7], and a high background of tubal disease, as suggested by the 73.7% tubal blockage in the earlier KATH series [12], may reduce the contrast between groups. That is only one of several possible explanations. The numbers were small (21 and 63 women), hydrosalpinx was recorded for only 84 of the 110 women with known perihepatic status, and women with obvious tubal disease may have been the ones whose tubes were described in detail, so selection and missing observations could equally account for the result. Differences in population and case mix from the Indonesian series are further possibilities.

Dye spillage and tubal occlusion did not differ either, and the point estimate for absent spillage pointed the other way (54.8% vs 63.4%). Proximal occlusion was recorded in 57–69% of tubes in both groups, which is very high. Proximal and distal occlusion arise from partly different processes, and proximal occlusion may be less closely linked to the peritoneal consequences of infection; in the early series cited above, none of 13 women with proximal obstruction had perihepatic adhesions [14]. This is plausible but untested here. Tube-specific denominators were only 11–14 in the perihepatic group, and the confidence intervals ran from about 0.2 to about 9. The data therefore neither show nor exclude a modest association.

Among Ghanaian women having hysterosalpingography for suspected tubal infertility, Chlamydia trachomatis was detected in 7.9% [18]. Current infection is a poor guide to tubal damage because the damage reflects past, often unrecognised, infection. Markers of cumulative past inflammation, such as perihepatic and pelvic adhesions, may therefore carry information that tests for current infection do not, and chlamydial serology should be added to future data collection.

## Tubo-ovarian orientation

Poor tubo-ovarian orientation was more frequent in women with perihepatic adhesions on both sides (left 52.6% vs 29.4%; right 47.1% vs 29.6%), with odds ratios of 2.63 and 2.10. Neither reached statistical significance, and the confidence intervals (0.82–8.60 and 0.61–7.11) show how uncertain the estimates are. A link is biologically plausible: peritubal and periovarian adhesions distort the relationship between the fimbrial end and the ovary, a feature that adnexal adhesion classifications are designed to capture [19]. Because the left and right sides come from the same women, they are not independent confirmations of one another. We regard the finding as hypothesis-generating and as a reason to record tubo-ovarian relationships and perihepatic status together in a larger sample.

## Clinical and reproductive history

None of the history variables tested was associated with perihepatic adhesions, but the data are very sparse. Only 2.9% of women with history data reported PID or STI, and only one woman in each group did so, which is strikingly low for a population in which tubal disease was so frequent. This is consistent with evidence that most women with tubal infertility have no history of clinically recognised PID, because much tubal damage follows subclinical or minimally symptomatic infection [20–22]. Under-reporting from stigma, limited recall, a ‘do not know’ response, or incomplete transcription of the history into notes may also contribute. Self-reported PID and STI are therefore weak proxies for true exposure, and their absence should not be used to dismiss a possible infective origin.

The number of sexual partners in the previous six months showed almost no variation (95.6% reported one) and does not capture the relevant exposure, which is cumulative: lifetime partners, age at first intercourse, partner treatment and past STI episodes were not recorded. A quarter of women (17 of 68) reported a previous termination of pregnancy, and 4.4% a previous ectopic pregnancy; neither differed by perihepatic status, but with three women with perihepatic adhesions reporting a termination and one an ectopic pregnancy, the analysis could detect only very large effects.

## Earlier menarche

Women with perihepatic adhesions had a lower median age at menarche (13 vs 14 years; p=0.014), based on 14 and 51 women. We present this as an exploratory observation that needs confirmation. Age at first intercourse was not collected, so we cannot test whether earlier sexual exposure to infection lies behind the finding, although earlier menarche has been linked to earlier sexual initiation in low- and middle-income countries [23]. Menarche was also recalled by women with a median age of 33, so a one-year difference lies within plausible recall error.

The finding must also be set against the number of comparisons: Tables 4 and 5 contain 19 tests, so about one nominally significant result would be expected by chance alone. Whether formal adjustment is appropriate is debated [24]. The key point is that the menarche result is less convincing than the association with pelvic or abdominal adhesions, which has stronger biological plausibility and supporting literature [11]. Both are best regarded as hypothesis-generating.

## Representativeness of the cohort

The records with sociodemographic data came from a highly selected group: 98.5% urban, 83.8% from the Ashanti Region and half with tertiary education. These characteristics are expected for a referral hospital that charges for laparoscopy, and they limit the extent to which the findings apply to rural or poorer women with infertility, who may have more untreated infection. Only 17% of records (68/397) carried these fields, so even the description of this group is partial.

## Strengths and limitations

The analysis has several strengths. It draws on a standardised registry with predefined fields, with separate codes for absent, not assessed and not documented findings. Missing status was never converted into a negative finding, which avoids the underestimate that would have resulted from counting the 277 undocumented records as absent. Exact methods were used throughout, which is appropriate for small counts, and every proportion is reported with its denominator.

The limitations are substantial. First, perihepatic status was missing for 69.8% of records, mostly for structural reasons (no dedicated field before 2025), so the documented proportion is not a prevalence and may be biased by selective recording, as discussed above. Complete-case analysis of the 2025–2026 records is likely less biased than it would be if missingness depended on patient characteristics, because the dominant cause was a change in recording practice. Even so, multiple imputation was not considered appropriate with this degree of missingness and so few auxiliary variables [25]. Second, history variables were available for only 15 women with and 52 without perihepatic adhesions, which allowed no multivariable adjustment and gave very wide intervals. All associations are crude and may be confounded, particularly by prior surgery. Third, ascertainment depended on the operating surgeon, with no standard definition applied, no grading of severity and no assessment of inter-observer agreement. Fourth, no microbiological, serological or histological data were available to confirm an infective cause or exclude tuberculosis, and HIV status was not recorded. Fifth, the unit of analysis was the registry record, and repeat laparoscopies in the same woman could not be excluded. Sixth, the records came from different recording periods, and the cohort was restricted to diagnostic laparoscopy with chromopertubation, so the findings may not apply to women having operative laparoscopy for infertility. Finally, the design is cross-sectional, so temporal and causal relationships cannot be established, and the study is from one hospital and may not generalise to other Ghanaian settings.

## Implications for practice and research

Two practical messages and one research direction follow. First, the upper abdomen should be inspected and its status recorded at every infertility laparoscopy, using the registry’s categories (present, absent, not assessed), together with a simple severity grade and laterality. The 2026 experience shows this is achievable. Second, perihepatic adhesions may be useful as a marker of more extensive adhesive disease and of probable past upper genital tract infection, which can inform discussion of the likely cause of infertility and, where current infection is suspected, STI testing and partner management. Third, whether the finding has prognostic value, for example for the outcome of tubal surgery or the timing of referral for assisted reproduction, is a question for future research. This study did not examine pregnancy, treatment success or live birth and cannot support such use. The registry’s prospective phase should add variables that this dataset lacked: chlamydial serology, lifetime partners and age at first intercourse, detailed surgical history, standardised adhesion scoring and reproductive outcomes. With a larger number of women with documented status, adjusted analyses of the associations reported here would become possible.

## Conclusions

Among the minority of women with documented status, about one in four had perihepatic adhesions at infertility laparoscopy at KATH, a proportion of the same order as in Cameroonian series, although missing documentation means that this is a documented proportion and not a prevalence. Perihepatic adhesions were crudely associated with more frequent pelvic or abdominal adhesions, an association that may be confounded by previous abdominal surgery. A possible link with poor tubo-ovarian orientation merits testing in a larger sample, and no clear association with hydrosalpinx, tubal occlusion or dye spillage was seen. History-based factors could not be assessed meaningfully because the data were sparse and probably under-reported, and the finding of earlier menarche is exploratory and needs confirmation. Routine and structured recording of upper-abdominal findings will allow robust estimates and adjusted analyses as the registry accrues.

## Data Availability Statement

The patient-level data contain sensitive reproductive and surgical health information and are not publicly available to protect participant confidentiality. Requests for access to de-identified data may be directed to the Komfo Anokye Teaching Hospital Institutional Review Board/Research and Development Unit and will be considered subject to institutional and ethics review.

## Acknowledgments

The authors thank the doctors of the Directorate of Obstetrics and Gynaecology who abstracted the registry data. During manuscript preparation, the authors used Anara, an AI research assistant, to assist with journal-style formatting, language editing, and reference checking. The authors reviewed and edited the AI-assisted output and take full responsibility for the accuracy and integrity of the manuscript.

## Supporting information

**S1 Checklist.** STROBE checklist for cross-sectional studies, with the location of each item in the manuscript.

## Notes

### Competing Interest Statement

The authors have declared no competing interest.

### Author Declarations

The KATH-MIGS Registry protocol was registered with the KATH Research and Development Unit and approved by the KATH Institutional Review Board (reference KATH IRB/AP/089/26 10 July 2026).

